# A tripartite collective action approach to prevention of heat-associated impacts on greenhouse agricultural worker health and safety in Jalisco, Mexico

**DOI:** 10.64898/2026.12.11.26370263

**Authors:** Gabriel Alejandro Real Ornelas, Diana Jaramillo, Yéssica María Calvario Casarrubias, Lyndsay Krisher, Miranda Dally, Amy Dye-Robinson, Karely Villarreal Hernandez, Madison Goering, Rebeca Velasco Reyna, Ricardo Alonso Rivera Beltrán, Armando Jehu Astudillo Velazquez, Carlos Fabricio Reynaga de Alba, Mauricio Hernández Avila, Lee S. Newman

**Affiliations:** Occupational Health Coordination, Instituto Mexicano del Seguro Social. Av. Cuauhtémoc 330, Building C, Ground Floor, Col. Doctores, C.P. 06720, México City, México; Centers for Health, Work & Environment, Colorado School of Public Health, University of Colorado, Anschutz Medical Campus. 13001 E. 17th Place, Mail Stop B119, Aurora, CO 80045, USA; Climate Impacts on Worker Health & Safety Center, Colorado School of Public Health, University of Colorado, Anschutz Medical Campus, 13001 E. 17th Place, Mail Stop B119, Aurora, CO 80045, USA; Department of Environmental and Occupational Health, Colorado School of Public Health, University of Colorado, Anschutz Medical Campus, 13001 E. 17th Place, Mail Stop B119, Aurora, CO 80045, USA; Independent Consultant, Unión 25, México City, México; Economic and Social Benefits Directorate, Instituto Mexicano del Seguro Social. Av. Paseo de la Reforma 476, Col. Juárez, Cuauhtémoc, C.P. 06600, Mexico City, Mexico; Department of Epidemiology, Colorado School of Public Health, University of Colorado Anschutz Medical Campus, 13001 E. 17th Place, Mail Stop B119, Aurora, CO 80045, USA; Division of Pulmonary Sciences and Critical Care Medicine, Department of Medicine, School of Medicine, University of Colorado Anschutz Medical Campus, 12631 E. 17th Avenue, Aurora, CO 80045, USA

## Abstract

**Background:** Agricultural workers often perform strenuous labor under high heat. Greenhouse cultivation, used to stabilize production and adapt to climate change, creates microclimates where temperatures exceed outdoor levels. This study characterized greenhouse heat exposures and metabolic demands among agricultural workers in Jalisco, Mexico, through a tripartite collaboration.

**Methods:** This repeated cross-sectional study assessed workers across different agricultural seasons via a partnership between the International Labour Organization (ILO), Mexican Social Security Institute (IMSS), and the University of Colorado. Methodologies included continuous environmental monitoring of Wet Bulb Globe Temperature (WBGT) inside and outside greenhouses, workload assessment via accelerometry and observation, biological sampling, and participatory surveys.

**Results:** A total of 411 participant evaluations were completed. Median WBGT inside greenhouses (31.3–33.0 °C) was significantly higher than in non-greenhouse areas (22.0–28.8 °C; p < 0.05). Inside WBGT values exceeded the 30 °C safety threshold during 61–75% of work hours, compared to ≤10% in non-greenhouse areas. Among 48 job tasks characterized, several exceeded metabolic demands of 400 kcal/h.

**Conclusion:** Greenhouse agriculture is characterized by prolonged hazardous heat exposures and high metabolic demands that frequently surpass safety levels. This study demonstrates the value of collective action between international and local institutions to document baseline risks. These findings lay the foundation for future kidney health and hydration analyses, informing evidence-based policies for worker protection in climate-impacted sectors.

## Introduction

According to the International Labour Organization (ILO), over 2.4 billion workers— 70% of the global workforce—are exposed to excessive heat each year (1). Rising temperatures and humidity are intensifying this risk, leading to more frequent and severe heat stress events and well-documented health impacts such as dehydration, heat exhaustion, heat stroke, impaired cognitive function, and chronic kidney disease (2–6), among others. These conditions impact productivity and threaten the economic and social well-being of workers, their families, and communities.

Heat stress occurs when heat absorbed by the body exceeds its capacity to dissipate it, resulting in physiological strain (6). Environmental factors such as air temperature, humidity, air movement, and solar radiation combine with metabolic heat from physical activity to determine total heat load (7, 8). The body responds through thermoregulatory mechanisms, including sweating, increased heart rate, and elevated skin and core temperatures, but when compensatory limits are exceeded, heat strain develops and can lead to cramping, exhaustion, heat stroke, or death (9, 10). Beyond acute illness, chronic outcomes linked to repeated heat exposure include kidney dysfunction, cardiovascular strain, and impaired cognitive performance (11–14).

Agricultural workers often perform long hours of physically demanding labor in extreme heat. Greenhouse cultivation, while protecting crops from weather variability and extending growing seasons (15), may expose workers to temperatures and humidity equal to or greater than outdoor conditions, offering an opportunity to assess health impacts and evaluate interventions that reduce harmful exposures and improve worker well-being. These enclosed environments can trap radiant heat, restrict airflow, and create microclimates significantly warmer than ambient outdoor conditions (16). Research in Almería, Spain, has established that the combination of high relative humidity and insufficient ventilation in plastic greenhouses frequently generates thermal conditions that surpass safe limits, necessitating strict work-rest regimes (16). Similarly, recent research in Korean greenhouses documented internal WBGT levels reaching peaks of 41.2–42.5 °C, up to 5.7 °C higher than simultaneous outdoor readings (p < 0.001) and exceeding the ISO 7243 reference limit for up to 10 hours daily (08:00– 18:00) (17). Despite employing both women and men, evidence on sex-specific risks remains limited, particularly for women who may face distinct physiological and social barriers to developing tolerance and adapting to heat (18). The combination of enclosed spaces, extreme heat, high exertion, and other environmental exposures may further exacerbate health risks.

To contextualize the magnitude of this industry, data from the Mexican Association of Protected Horticulture (AMHPAC) as of March 2026 indicates a national network of 245 partner companies operating across 22 states, covering 9,627 hectares of protected agriculture and generating nearly 80,000 direct jobs (19). Cross-referencing this with IMSS Employer Registry records reveals that 206 of these companies maintain formal employer registrations, providing social security coverage to 56,087 agricultural workers in 2026. Demographically, this formal workforce is characterized by a substantial female participation (41.3%) and a predominantly young profile, with nearly half (49.8%) of all employees aged between 20 and 34 years. Furthermore, the industry exhibits high seasonal mobility; workforce size across companies experiences a median variation of 33.5%, reaching 44.9% in medium and large-scale agribusinesses (51 or more employees). Employment typically follows a cyclical pattern, peaking during the first and third quarters and reaching its lowest point during the second quarter of the year. In response to persistent rates of heat-related illness across international supply chains, the ILO’s Vision Zero Fund (VZF), implemented a technical cooperation project in Mexico, financed by the U.S. Department of Labor (USDOL) and supported by funding from the Mexican Social Security Institute. The project, *Improving Workers’ Occupational Safety and Health in the chili pepper and tomato value Chains in Mexico*, included a line of action in alliance with the Mexican Social Security Institute (IMSS) and the Centers for Health, Work & Environment (CHWE) at the University of Colorado, focused on reducing climate-induced heat stress among tomato and bell pepper greenhouse workers in Jalisco. Its objectives are to 1) examine climate-related exposures and their health impacts in two agribusinesses, 2) apply community-based participatory research to design and communicate context-appropriate recommendations, and (3) develop evidence-based guidance to inform policies across Mexico and beyond. Further information regarding the project’s initiatives can be found on the Vision Zero Fund website: https://vzf.ilo.org/es/countries/mexico-2/

To carry out this project, we applied a Total Worker Health® (TWH) approach, developed by the U.S. CDC’s National Institute for Occupational Safety and Health (NIOSH) (20, 21) which is synergistically aligned with the Entornos Laborales Seguros y Saludables (ELSSA) program, the Mexican adaptation of this framework developed by IMSS (22). TWH and ELSSA integrate occupational safety with health promotion to prevent illness and advance well-being through both environmental and individual-level interventions, recognizing that climate-related factors often interact with broader social determinants that compound vulnerability to heat stress.

This paper characterizes heat and humidity exposures and metabolic demands of greenhouse work as part of the larger study, providing a baseline characterization of work and environmental conditions, and foundation for future analyses and policy action.

## Methods

This project was implemented in the state of Jalisco, Mexico, beginning in July 2023. Two greenhouse agribusinesses—one producing tomatoes and the other bell peppers— were strategically selected based on their year-round protected agriculture operations and relevance to national and international supply chains. See Figures 1a and 1b for photographs of working conditions. A Memorandum of Understanding established between CHWE and IMSS in December 2021 facilitated coordinated field operations and laboratory support.

**Figure 1.**
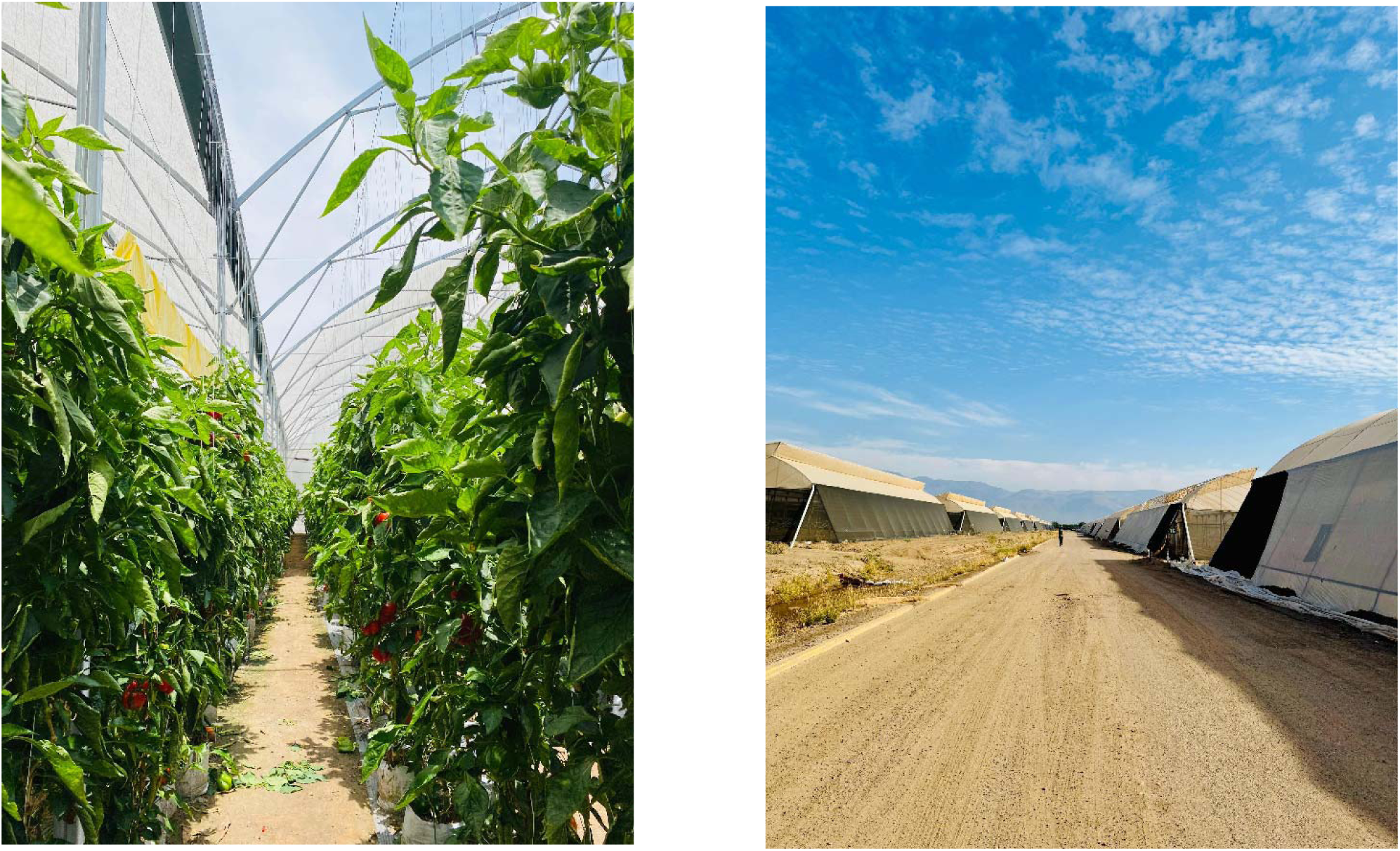
Overview of the studied agricultural workplaces. (a) Interior view of a greenhouse showing bell pepper crop rows during a Wet Bulb Globe Temperature (WBGT) assessment. Photograph courtesy of Ariana Rubio, International Labour Organization (ILO) Mexico. (b) Large-scale greenhouse facilities at the tomato plantation study site. Photograph courtesy of Lee Newman, Centers for Health, Work & Environment.

### Study Population and Design

Eligible participants were male and female greenhouse workers actively employed at the time of each field visit. Workers who were pregnant were excluded. No exclusions were applied based on pre-existing health conditions. Participation was voluntary, and written informed consent was obtained before enrollment. Workers were informed that they could withdraw at any time without adverse consequences. The study protocol, including all qualitative and quantitative research procedures, was approved by the Colorado Multiple Institutional Review Board (COMIRB #22-2401) and the IMSS National Committee on Health Research Ethics (R-2023-78-050; F-CNIC-2022-121).

This was a longitudinal observational study conducted in two greenhouse companies, with data collection during three site visits spanning seeding and harvesting periods. At each visit, workers present during fieldwork formed short-term cohorts from whom pre- and post-shift measurements were obtained. However, reflecting the high mobility that characterizes agricultural workers in Mexico, these cohorts were highly dynamic at every fieldwork stage. This design enabled within-shift evaluation of occupational heat exposure and metabolic load and provided repeated cross-sectional samples across time and companies to capture variability in workforce composition, tasks, and environmental conditions. We hypothesized that occupational heat exposure would be higher inside greenhouses to non-greenhouse locations at the worksites.

### Data Collection

Environmental and metabolic load measures were collected during each visit.

Heat exposure was characterized using multiple approaches. Wet Bulb Globe Temperature (WBGT) was measured with four 3M (Maplewood, MN, USA) QUESTemp 34 Thermal Environmental Monitors—three inside greenhouses and one in the packing area. WBGT (degrees Celsius, °C) and relative humidity (RH, %) were logged every 30 minutes. Non-greenhouse measurements were performed in the packing area during visits 1 and 2 and outdoors near the packing area during visit 3 because the packing area was idle at that time. Greenhouse WBGT values were calculated using outdoor equations that account for solar load, and packing area values using indoor equations, in accordance with the Mexican Ministry of Labor standard (NOM-015-STPS). Personal exposure was further assessed with small wireless sensors (Hygrochron™ iButtons, model DS1923, Maxim Integrated, San Jose, CA, USA) attached to workers’ shoes, recording ambient temperature (°C) and RH (%) every two minutes.

Metabolic load was evaluated through observational assessments using methodology NTP No. 1011 (*Determination of Energy Metabolism by Tables*), developed by the National Institute of Safety and Hygiene at Work of Spain. This method categorizes work activities, estimates energy expenditure for each, and classifies overall workday metabolic load based on total watts/m².

A baseline survey was administered by native Spanish speakers and collected demographic data as part of a study’s larger questionnaire that also included occupational, and health history data.

Field activities were conducted by multidisciplinary teams from IMSS, ILO, and CHWE. The certificated IMSS Regional Laboratory of Occupational and Environmental Health (Laboratorio de Salud en el Trabajo y Ambiental de Occidente) oversaw logistics and processing of biological samples.

### Statistical Analysis

Participant demographics, occupational characteristics, and workload estimations were summarized using descriptive statistics. For environmental exposure data, continuous variables such WBGT and Relative Humidity were presented as medians with 25th–75th percentiles due to their non-normal distribution. Non-parametric tests were employed for statistical comparisons of these environmental variables. Specifically, the paired Wilcoxon signed-rank test was used for comparisons between locations within the same visit; the Kruskal-Wallis test was used for comparisons across different days or visits; and the Mann-Whitney U test was used for comparisons between the two companies. A p-value of < 0.05 was considered statistically significant. All data processing, analysis, and visualization were performed using R statistical software (version 4.3.2 or later) and primarily the tidyverse suite of packages (ggplot2, dplyr).

For a comprehensive visual analysis, multi-panel plots were generated to display the hourly evolution of environmental variables. The plots were faceted by visit and relative measurement day to enable direct comparison of thermal load trends throughout the workday and across different sampling conditions. Specific details of the graphical representation are described in the figure captions.

## Results

Across the three field visits, participant demographics and work conditions varied by crop and agricultural season (Table 1). During the first field visit (June 2023), data were collected from 162 participants (119 tomato and 43 bell pepper workers) while both greenhouses were in their planting season. The second field visit (April 2024) included 101 participants (47 tomato and 54 bell pepper workers), while the tomato greenhouse was in its growing season, and the bell pepper greenhouse was in the harvest season during which the workforce expands. The third field visit (October 2024) involved 129 participants (94 tomato and 35 bell pepper workers), coinciding with the cleaning and preparation season for tomato production and peak harvest for bell peppers. The mean age of tomato workers was 35 years and 31 years for bell pepper workers, with an overall balanced gender distribution across visits. Tomato workers generally had longer tenure in agriculture (3–12 years) than bell pepper workers (1–5 years), reflecting differences in workforce stability between companies and production cycles.

**Table 1.** Study participant demographics.

| **Variable** | **June 2023 (Visit 1)** |  | **April 2024 (Visit 2)** |  | **October 2024 (Visit 3)** |  |
|  | **Tomato** | **Bell Pepper** | **Tomato** | **Bell Pepper** | **Tomato** | **Bell Pepper** |
|---|---|---|---|---|---|---|
| **Total N** | 119 | 43 | 47 | 54 | 94 | 35 |
| **Gender** |  |  |  |  |  |  |
| *Male* | 60 (51%) | 23 (53%) | 29 (62%) | 24 (44%) | 47 (50%) | 18 (51%) |
| *Female* | 59 (49%) | 20 (46%) | 18 (38%) | 30 (55%) | 47 (50%) | 17 (49%) |
| **Mean age (SD)<sup>1</sup>** | 38 (12) | 37 (14) | 41 (13) | 35 (12) | 35 (12) | 31 (15) |
| **Mean tenure in position (SD)** | 5 (7) | 1 (1) | 6 (8) | 2 (1) | 3 (4) | 1 (1) |
| **Mean tenure in all agriculture (SD)** | 9 (9) | 4 (6) | 12 (12) | 2 (5) | 8 (9) | 5 (4) |
| **Education Level<sup>2</sup>** |  |  |  |  |  |  |
| *Cannot read or write* | 4 (2%) |  | 2 (2%) |  | 2 (1%) |  |
| *Incomplete primary education* | 18 (11%) |  | 8 (8%) |  | 11 (8%) |  |
| *Complete primary education* | 30 (19%) |  | 17 (17%) |  | 23 (16%) |  |
| *Incomplete secondary education* | 8 (5%) |  | 3 (3%) |  | 3 (2%) |  |
| *Complete secondary education* | 49 (30%) |  | 36 (36%) |  | 39 (27%) |  |
| *Incomplete high school education* | 7 (4%) |  | 7 (7%) |  | 9 (6%) |  |
| *Complete high school education* | 23 (14%) |  | 18 (18%) |  | 18 (12%) |  |
| *University* | 22 (14%) |  | 10 (10%) |  | 24 (16%) |  |
| *Postgraduate* | 1 (1%) |  | --- |  | --- |  |

<sup>1</sup>SD = Standard deviation
<sup>2</sup>Data were not disaggregated by company due to low counts in some cells of levels of education.

### Exposure conditions

WBGT values were consistently higher inside the greenhouses compared to non-greenhouse areas (packing or outdoor reference sites) across all visits. Tomato facilities recorded the highest WBGT levels, with median temperatures 5–7 °C higher than in bell pepper facilities (p < 0.001). Within each company, WBGT inside the greenhouses exceeded outside levels by 2–5 °C (all p < 0.05) (Table 2).

**Table 2.** Wet Bulb Globe Temperature (WBGT) inside and outside the greenhouse by visit.

| **Company** | **Visit** | **Greenhouse** |  | **Non-Greenhouse** |  | **ΔWBGT** | **p-value** |
|  |  | **WBGT °C** | **% time >30 °C** | **WBGT °C** | **% time >30 °C** |  |  |
|---|---|---|---|---|---|---|---|
| **Bell Pepper** | 1 | 26.8 [21.0–31.6] | 33 | 23.6 [19.7–26.0] | 0 | 3.4 [1.1–5.6] | **0.0350** |
|  | 2 | 26.3 [21.1–27.7] | 8 | 22.0 [18.3–24.2] | 0 | 3.0 [2.2–4.1] | **0.0005** |
|  | 3 | 24.5 [22.4–26.9] | 3 | 22.2 [20.8–23.1] | 0 | 2.2 [1.6–4.1] | **<0.0001** |
| **Tomato** | 1 | 33.0 [30.0–34.5] | 75 | 28.0 [26.3–29.3] | 10 | 4.8 [3.6–5.6] | **<0.0001** |
|  | 2 | 31.3 [28.1–33.1] | 61 | 26.0 [24.1–27.7] | 0 | 4.8 [3.7–5.5] | **<0.0001** |
|  | 3 | 31.9 [29.5–33.5] | 68 | 28.8 [26.5–29.9] | 24 | 3.4 [2.6–4.2] | **<0.0001** |

**Footnote:** WBGT values are shown as median [25th–75th percentile]. ΔWBGT corresponds to the difference between greenhouse and non-greenhouse values (Greenhouse – Non-Greenhouse). Comparisons were performed using the paired Wilcoxon signed-rank test. The 30 °C cut-off represents the occupational exposure limit for strenuous physical work according to Mexican standard NOM-015-STPS-2001.

Values are shown as median [25th–75th percentile]. Comparisons between greenhouse and non-greenhouse locations were performed using the paired Wilcoxon signed-rank test.

Tomato greenhouse WBGT medians were slightly but significantly lower in the second and third visits compared with the first (median 31.3 °C and 31.9 °C vs. 33.0 °C in visit 1, p<0.01; Table 2). Despite expectations of higher values during the dry season, tomato exposures remained consistently above 30 °C for >60% of the workday in all visits (Table 2). In contrast, bell pepper greenhouses showed lower absolute levels (24– 27 °C) and WBGT did not differ significantly across visits (p>0.10), with exceedances above 30 °C being rare (<10% of work time). RH varied markedly by season: in tomato facilities, RH dropped to ∼23% during the dry season (visit 2) compared with ∼36% in the rainy season (visit 1), while bell peppers maintained higher humidity overall (48– 74% inside greenhouses), with seasonal fluctuations of similar magnitude (Table 3).

While absolute levels differed by company and season, greenhouse microclimates provide relatively consistent exposures across short timeframes. WBGT values did not differ significantly across consecutive measurement days in tomato greenhouses (p>0.25), indicating relatively stable heat exposures within a given week. In bell pepper facilities, modest day-to-day fluctuations were observed (median range ±2–3 °C), but these differences did not reach statistical significance (p>0.05).

In both companies, WBGT inside greenhouses increased progressively through the workday, peaking in the afternoon while RH showed the opposite pattern (Fig. 2, tomatoes; Fig 3, bell peppers). For the tomato company, non-greenhouse values correspond to the packing area in visits 1 and 2, and to an outdoor reference area in visit 3, since no packing activities were conducted at that time. Non-parametric comparisons for WBGT and RH are provided in Supplemental Appendix Tables.

**Figure 2.**
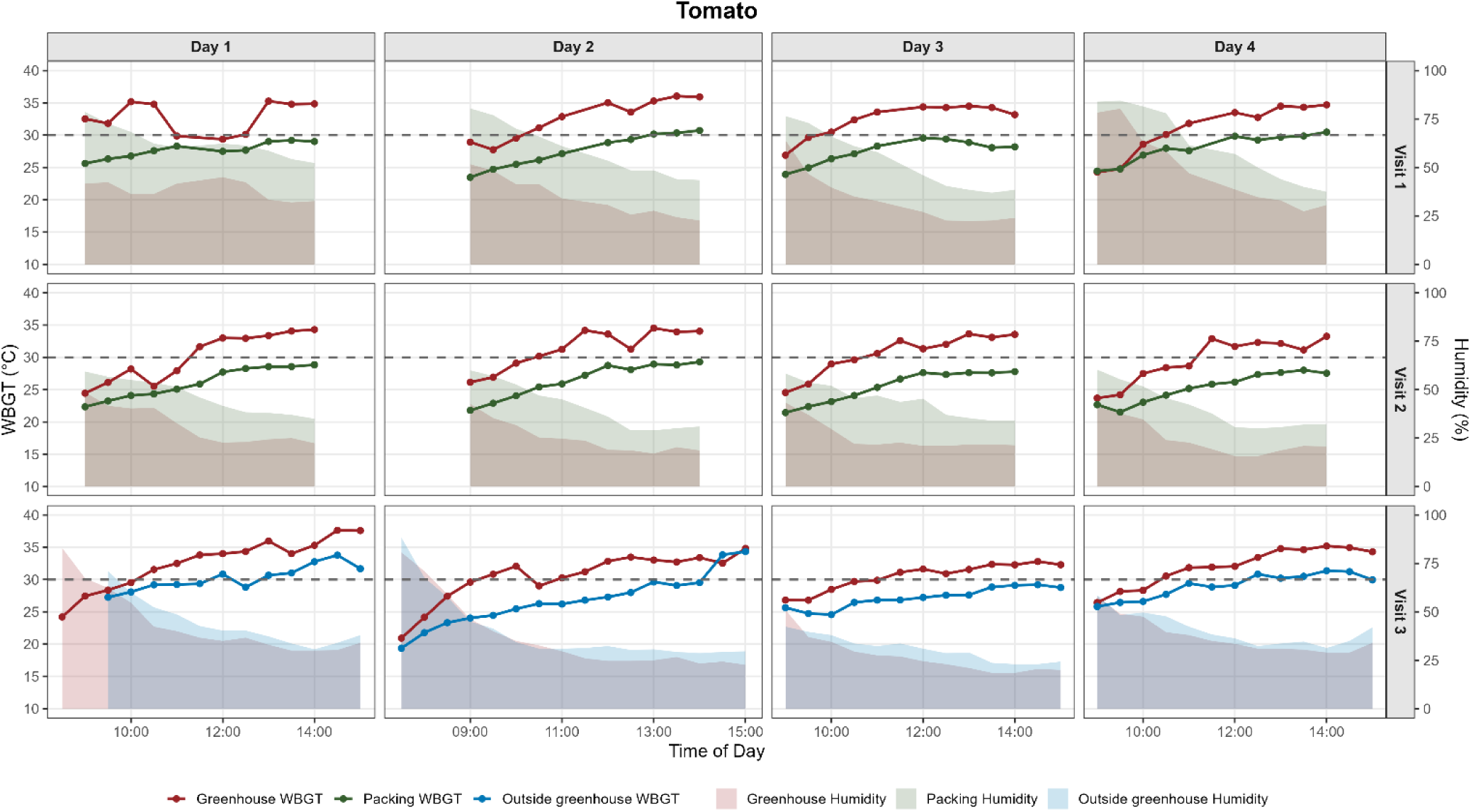
Trends in Wet Bulb Globe Temperature (WBGT) and relative humidity (RH) across three field visits at the Tomato company. Each panel represents a unique measurement day, faceted by visit. Colored lines indicate the WBGT, and the corresponding shaded areas represent the RH for each location, as detailed in the legend. For this company, “Packing” was measured in Visits 1 and 2, while “Outside greenhouse” was measured in Visit 3 when no packing activities occurred. The dashed horizontal line marks the 30 °C threshold.

**Figure 3.**
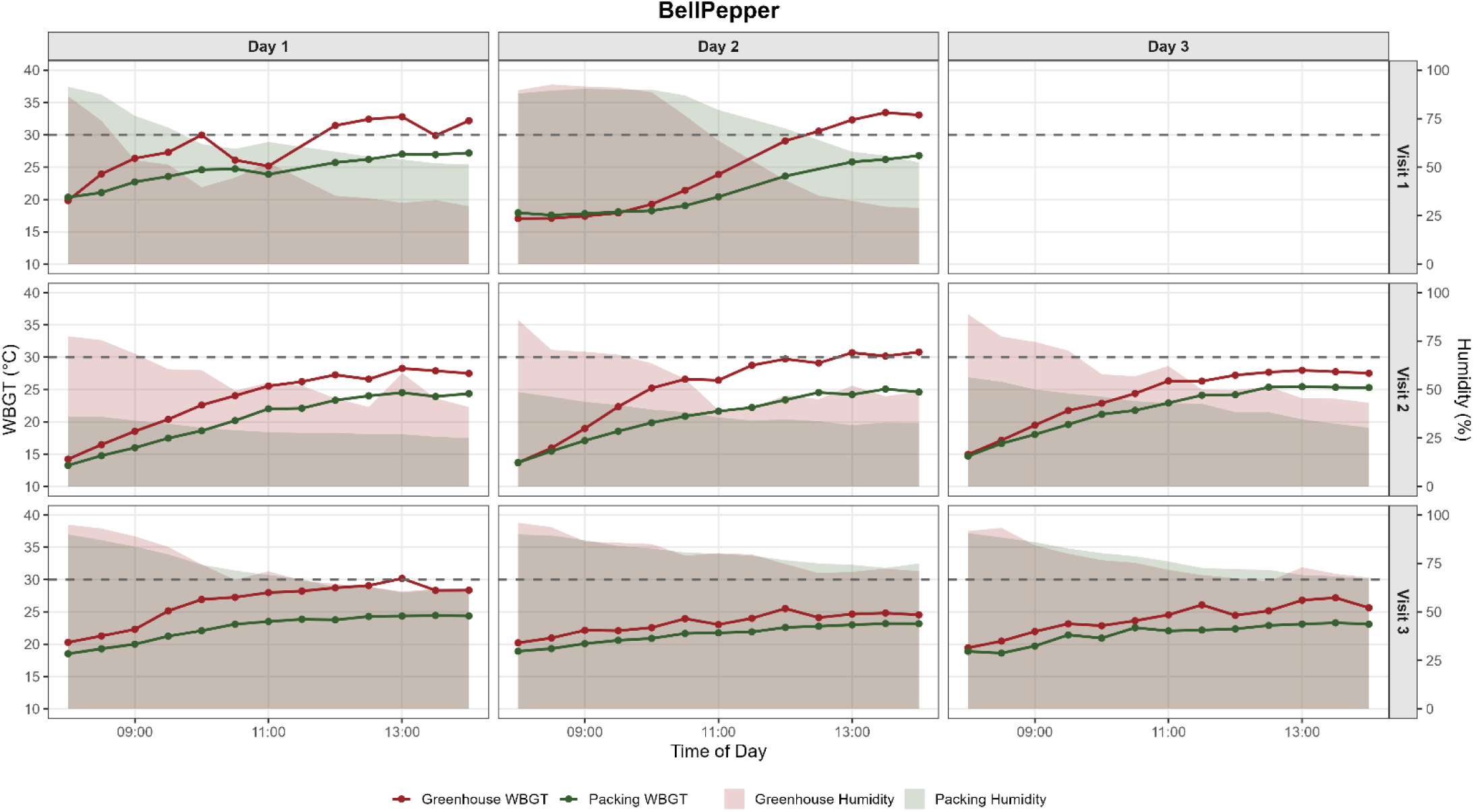
Trends in Wet Bulb Globe Temperature (WBGT) and relative humidity (RH) across three field visits at the Bell Pepper company. Each panel represents a unique measurement day, faceted by visit; the empty panel for Day 3 of Visit 3 corresponds to a non-evaluated day. Colored lines indicate the WBGT, and the corresponding shaded areas represent the RH for each location, as detailed in the legend. The dashed horizontal line marks the 30 °C threshold.

### Job description and workload

Across the three field visits, we evaluated 31 work activities in the tomato company and 17 in the bell pepper company. In the tomato company, one activity had a very high metabolic cost (raking tomato), while several tasks fell in the high workload category, including tomato harvesting with a shovel, removing substrate, sweeping furrows, digging furrow holes, and loading/unloading rods onto or from platforms (Fig. 4). In the bell pepper company, two activities reached the very high category (product output through the tunnel and fruit hauling to the tunnel under supervision), and multiple activities were classified as high, such as transporting substrate with a wheelbarrow, unloading fruit boxes onto vehicles, unloading fruit boxes from vehicles, and receiving fruit boxes (Fig. 4).

**Figure 4.**
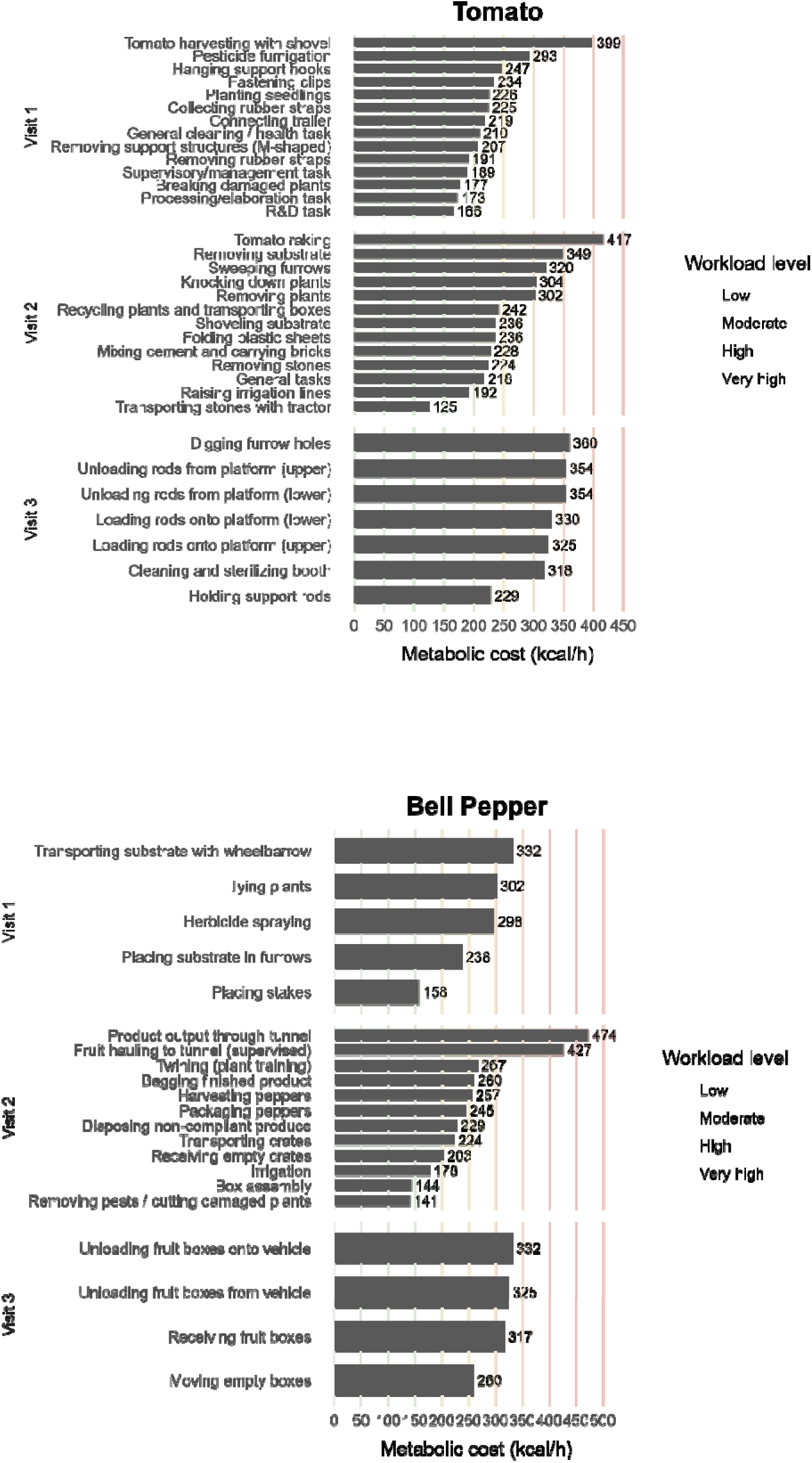
a,b. Metabolic cost (kcal/h) of work activities in bell pepper and tomato companies across three field visits. Bars represent the estimated metabolic cost for each activity, and background shading indicates workload categories according to standard thresholds: low (<200 kcal/h), moderate (200–299 kcal/h), high (300–399 kcal/h), and very high (≥400 kcal/h). Activities were classified individually, and only tasks observed during each visit are shown.

## Discussion

This study documents occupational heat exposures among greenhouse workers in Jalisco, Mexico, and provides the methodological foundation for subsequent analyses of health outcomes. By conducting repeated cross-sectional measurements across three visits in two companies, we were able to capture variability in environmental conditions, tasks, and workforce composition. Our results confirm that greenhouse agriculture generates consistently higher WBGT values than non-greenhouse areas, frequently exceeding the occupational exposure threshold of 30 °C for strenuous work (NOM-015-STPS-2001; ISO, 2017).

A key finding was the heterogeneity in exposures between crops and companies. Tomato greenhouses showed systematically higher WBGT and lower relative humidity compared to bell pepper facilities, and workers were engaged in tasks with higher estimated metabolic demands. These differences suggest that workplace conditions and risk profiles are not uniform, underscoring the need for company- and crop-specific preventive strategies. While WBGT medians in tomato facilities exceeded 30 °C during most of the workday, exceedances were rare in bell pepper facilities, reinforcing the importance of tailoring interventions to each production setting.

Across visits, greenhouse WBGT values remained consistently elevated, although differences between seasons were less pronounced than expected. This relative stability may reflect greenhouse microclimates that buffer external variation but still sustain high internal heat loads. Together, the findings demonstrate that workers experience both sustained exposure to high temperatures and substantial variability across companies and time points, conditions that may contribute to cumulative health risks.

These results are particularly relevant in the context of Jalisco, where chronic kidney disease of unknown etiology (CKDu) has emerged as a major public health concern and where certain municipalities have been classified as environmental emergency zones due to high incidence and mortality rates (11, 23). Understanding this risk requires recognizing the broader issue of agricultural workers in Mexico. This highly mobile workforce faces deeply entrenched structural inequalities, including precarious working and living conditions, low wages, and a cumulative physical toll across multiple agricultural sectors. According to the National Council for the Evaluation of Social Development Policy (CONEVAL), a vast majority of these workers lack formal contracts and access to social security or regular healthcare services (24). This structural vulnerability exacerbates the health impacts of occupational hazards, including heat stress. While the link between heat stress and CKDu is highly plausible (25), this condition has been reported in Mexico long before the recent expansion of greenhouse agribusiness in the region. CKDu is a complex, multifactorial disease involving a distinct interplay of environmental, genetic, and socioeconomic determinants, including nephrotoxicants and infections (26). Therefore, while the greenhouse industry may be contributing to the problem through heat and other hazards, there are likely other regional determinants driving the epidemic. Nevertheless, heat stress remains a ubiquitous and inescapable component of the agricultural work environment, especially in greenhouses. The evidence presented here reinforces the plausibility that occupational heat exposure contributes to the excess renal disease observed in the region, in interaction with other hazards such as pesticides, dehydration, and heavy workload. Future analyses from the parent study will examine renal as well as other health endpoints in this cohort.

Climate projections further highlight the urgency of this problem. Long-term analyses indicate a steady increase in average temperatures across Jalisco, with rises of up to 0.8 °C in recent decades and projections of continued warming (27, 28). As protected agriculture expands globally as an adaptive strategy to climate change (ILO, 2021; IDB, 2019), greenhouse workers are expected to face even greater heat-related risks unless protective measures are implemented. While it is possible that conditions inside greenhouses will be maintained at these documented high levels of heat, consideration needs to be given to the ability of workers to recover when outdoor and home ambient temperatures rise.

This article establishes baseline evidence of environmental and occupational conditions in greenhouse agriculture, particularly in Mexico, and outlines the methodology for subsequent phases of research. Future analyses will focus on linking measured exposures to acute health outcomes (e.g., hydration status, renal biomarkers, cognitive and motor performance) and on the design of workplace interventions tailored to the specific risk profiles of each company. By documenting heterogeneity in exposures and workload demands, our findings support the development of targeted, evidence-based programs to mitigate heat stress in protected agriculture.

## Strengths and limitations

A major strength of this study was the tripartite collaboration between the ILO, IMSS, and the Colorado School of Public Health. This partnership enabled access to a vulnerable agricultural workforce by combining IMSS’s clinical infrastructure and local expertise, the university’s research and analytical capacity, and the ILO’s policy leadership and financial support through the Vision Zero Fund support from US DOL. Together, these institutions built local capacity and ensured the study was both scientifically rigorous and of practical relevance. Engagement of both workers and employers enhanced the feasibility and sustainability of potential workplace interventions.

Limitations included high workforce turnover and loss to follow-up due to seasonal migration and employment instability, which restricted the ability to track individuals over time. Consequently, results represent repeated cross-sectional snapshots rather than longitudinal trajectories. The focus on two companies in one region may limit generalizability. Despite these challenges, the collaborative model and robust data collection offer a strong foundation for developing context-specific interventions to protect agricultural workers’ health in a warming climate.

## Conclusion

Greenhouse agriculture presents high occupational heat exposure that frequently exceeds occupational safety thresholds. The high metabolic load of greenhouse job tasks increases the likelihood of adverse health consequences.

## Data Availability

All data produced in the present study are available upon reasonable request to the authors

## Funding Source

### Improving workers’ occupational safety and health in selected supply chains in Mexico – A Vision Zero Fund Project

Funding is provided by the United States Department of Labor under cooperative agreement number IL-35872-20-75-K. One-hundred percent of the total costs of the project or program is financed with Federal funds, for a total of $5.15 million US dollars. This material does not necessarily reflect the views or policies of the United States Department of Labor, nor does mention of trade names, commercial products, or organizations imply endorsement by the United States Government.

## Acknowledgements

This project was conducted by the Centers for Health, Work & Environment, Colorado School of Public Health, University of Colorado, under agreement with the International Labour Organization (Vision Zero Fund). It was implemented under a Memorandum of Understanding between the Mexican Institute of Social Security (El Instituto Mexicano del Seguro Social, IMSS) and the Colorado School of Public Health, University of Colorado Denver, Anschutz Medical Campus. This work includes intellectual property developed with funds provided through the International Labour Organization (ILO). However, it is not an ILO publication and does not necessarily reflect the ILO’s views or policies. This work has not been prepared, reviewed, or endorsed by the ILO. The ILO disclaims all responsibility for its content and accuracy, which rest solely with its author(s). We also wish to thank Ana Maria Mora, MD, PhD, University of California at Berkeley and Esteban Gudayol-Ferré, PhD, Universidad Michoacana de San Nicolás de Hidalgo.

## References

1. Scott N, Graczyk H, Papandrea D. Ensuring safety and health at work in a changing climate: global report. ILO; 2024.

2. Dally M, Butler-Dawson J, Krisher L, et al. The impact of heat and impaired kidney function on productivity of Guatemalan sugarcane workers. PLoS One 2018;13(10):e0205181.

3. Kjellstrom T, Freyberg C, Lemke B, et al. Estimating population heat exposure and impacts on working people in conjunction with climate change. Int J Biometeorol 2018;62(3):291–306.

4. Xiang J, Hansen A, Pisaniello D, et al. Extreme heat and occupational heat illnesses in South Australia, 2001-2010. Occup Environ Med 2015;72(8):580–586.

5. Glaser J, Lemery J, Rajagopalan B, et al. Climate Change and the Emergent Epidemic of CKD from Heat Stress in Rural Communities: The Case for Heat Stress Nephropathy. Clin J Am Soc Nephrol 2016;11(8):1472–1483.

6. Parsons K. Human thermal environments: the effects of hot, moderate, and cold environments on human health, comfort and performance. 2nd ed. CRC press; 2007.

7. National Institute for Occupational Safety and Health (NIOSH). Occupational Exposure to Heat and Hot Environments: Revised Criteria 2016. Department of Health and Human Services, CDC; 2016.

8. Tustin AW. Evaluation of occupational exposure limits for heat stress in outdoor workers—United States, 2011–2016. MMWR Morb Mortal Wkly Rep 2018;67(26):733–738.

9. Cramer MN, Jay O. Biophysical aspects of human thermoregulation during heat stress. Auton Neurosci 2016;196:3–13.

10. Crandall CG, Wilson TE. Human cardiovascular responses to passive heat stress. Compr Physiol 2011;5(1):17–43.

11. Aguilar-Ramirez D, Raña-Custodio A, Villa A, et al. Decreased kidney function and agricultural work: a cross-sectional study in middle-aged adults from Tierra Blanca, Mexico. Nephrol Dial Transplant 2021;36(6):1030–1038.

12. Hansson E, Glaser J, Jakobsson K, et al. Pathophysiological mechanisms by which heat stress potentially induces kidney inflammation and chronic kidney disease in sugarcane workers. Nutrients 2020;12(6):1639.

13. Schlader Z, Hostler D, Parker M. The potential for renal injury elicited by physical work in the heat. Nutrients 2019;11(9):2087.

14. Taylor L, Watkins SL, Marshall H, et al. The impact of different environmental conditions on cognitive function: a focused review. Front Physiol 2016;6:372.

15. Farvardin M, Taki M, Gorjian S, et al. Assessing the physical and environmental aspects of greenhouse cultivation: A comprehensive review of conventional and hydroponic methods. Sustainability 2024;16(3):1273.

16. Callejón-Ferre AJ, Manzano-Agugliaro F, Díaz-Pérez M, et al. Improving the climate safety of workers in Almería-type greenhouses in Spain by predicting the periods when they are most likely to suffer thermal stress. Appl Ergon 2011;42(3):393–400.

17. Jung W, Kim H. Evaluation of heat stress levels inside greenhouses during summer in Korea. Int J Environ Res Public Health 2022;19(19):12497.

18. Reid A, Schenker MB. Hired farmworkers in the US: Demographics, work organisation, and services. Am J Ind Med 2016;59(8):644–655.

19. Asociación Mexicana de Horticultura Protegida (AMHPAC). Socios - Mapa Mensual. 2026. Available from: https://amhpac.org/es/index.php/en/socios/mapa-mensual [accessed 20 April 2026].

20. Dally M, Krisher L, Jaramillo D, et al. A Systems-Based Approach for the Prevention of Heat-Associated Kidney Disease in Latin American Workers. Ann Glob Health 2025;91(1):53.

21. Tamers SL, Chosewood LC, Childress A, et al. Total Worker Health® 2014– 2018: the novel approach to worker safety, health, and well-being evolves. Int J Environ Res Public Health 2019;16(3):321.

22. Robledo Aburto Z, Hernandez-Velarca A, Hernandez-Avila M, Faba-Beamont G, et al. Entornos seguros y saludables: la experiencia del programa ELSSA en México. Instituto Mexicano del Seguro Social. ISBN 978-607-26991-0-6, 2025.

23. Garcia-Garcia G, Jha V. Chronic kidney disease in disadvantaged populations. Braz J Med Biol Res 2015;48(5):377–381.

24. Consejo Nacional de Evaluación de la Política de Desarrollo Social (CONEVAL). Estudio sobre la población jornalera agrícola en México 2024. Ciudad de México: CONEVAL; 2024. Available from: https://www.coneval.org.mx/EvaluacionDS/PP/CEIPP/Documents/Informes/Estudio_PJA.pdf

25. Correa-Rotter R, Wesseling C, Johnson RJ. CKD of unknown origin in Central America: the case for a Mesoamerican nephropathy. Am J Kidney Dis. 2014;63(3):506–520. doi:10.1053/j.ajkd.2013.10.06

26. Argaiz, Eduardo R. et al. La carga de enfermedad renal crónica en México. Análisis de datos basado en el estudio Global Burden of Disease 2021. Gac. Méd. Méx, 2023;159(6):501–508. 10.24875/gmm.23000393

27. Davydova Belitskaya V, Godinez Carvente AL, Navarro Rodriguez R, et al. Comparative analysis of average temperature trends in Jalisco, Mexico, based on original and homogenized series to estimate signs of Climate Change. J Environ Sci Nat Resour 2019;5(15):1–10.

28. Instituto Nacional de Ecología y Cambio Climático (INECC). Escenarios de cambio climático. https://www.gob.mx/inecc/acciones-y-programas/escenarios-de-cambio-climatico-80126; 2017 [accessed 13 January 2026].

