## Supplement Tables for "A tripartite collective action approach to prevention of heat-associated impacts on greenhouse agricultural worker health and safety in Jalisco, Mexico"

**Appendix tables**

**Supplementary Table S2a. Nonparametric comparisons of Wet Bulb Globe Temperature (WBGT)**

| **Company** | **Location** | **Comparison** | **Grouping** | **p-value** |
| --- | --- | --- | --- | --- |
| Bell Pepper | Greenhouse | Between days | Day (within Visit 1) | 0.204 |
| Bell Pepper | Greenhouse | Between days | Day (within Visit 2) | 0.371 |
| Bell Pepper | Greenhouse | Between days | Day (within Visit 3) | **0.0117** |
| Bell Pepper | Greenhouse | Between visits | Visits 1–3 | 0.220 |
| Bell Pepper | Non-Greenhouse | Between days | Day (within Visit 1) | **0.0267** |
| Bell Pepper | Non-Greenhouse | Between days | Day (within Visit 2) | 0.464 |
| Bell Pepper | Non-Greenhouse | Between days | Day (within Visit 3) | 0.151 |
| Bell Pepper | Non-Greenhouse | Between visits | Visits 1–3 | 0.166 |
| Tomato | Greenhouse | Between days | Day (within Visit 1) | 0.499 |
| Tomato | Greenhouse | Between days | Day (within Visit 2) | 0.504 |
| Tomato | Greenhouse | Between days | Day (within Visit 3) | 0.249 |
| Tomato | Greenhouse | Between visits | Visits 1–3 | **0.0266** |
| Tomato | Non-Greenhouse | Between days | Day (within Visit 1) | 0.831 |
| Tomato | Non-Greenhouse | Between days | Day (within Visit 2) | 0.251 |
| Tomato | Non-Greenhouse | Between days | Day (within Visit 3) | 0.540 |
| Tomato | Non-Greenhouse | Between visits | Visits 1–3 | **0.00227** |
| Tomato vs. Bell Pepper | Greenhouse | Between companies | Visit 1 | **<0.001** |
| Tomato vs. Bell Pepper | Greenhouse | Between companies | Visit 2 | **<0.001** |
| Tomato vs. Bell Pepper | Greenhouse | Between companies | Visit 3 | **<0.001** |
| Tomato vs. Bell Pepper | Non-Greenhouse | Between companies | Visit 1 | **<0.001** |
| Tomato vs. Bell Pepper | Non-Greenhouse | Between companies | Visit 2 | **<0.001** |
| Tomato vs. Bell Pepper | Non-Greenhouse | Between companies | Visit 3 | **<0.001** |

**Footnote (S2a):** p-values reflect nonparametric comparisons. *Between-day* and *between-visit* analyses were conducted using the Kruskal–Wallis test on WBGT. *Between-company* comparisons (Tomato vs. Bell Pepper), stratified by visit and location (Greenhouse vs. Non-Greenhouse), were conducted using the Mann–Whitney U test.

**Supplementary Table S2b. Nonparametric comparisons of Relative Humidity (RH)**

| **Company** | **Location** | **Comparison** | **Grouping** | **p-value** |
| --- | --- | --- | --- | --- |
| Bell Pepper | Greenhouse | Between days | Day (within Visit 1) | 0.198 |
| Bell Pepper | Greenhouse | Between days | Day (within Visit 2) | **0.007** |
| Bell Pepper | Greenhouse | Between days | Day (within Visit 3) | 0.639 |
| Bell Pepper | Greenhouse | Between visits | Visits 1–3 | **0.007** |
| Bell Pepper | Non-Greenhouse | Between days | Day (within Visit 1) | **0.034** |
| Bell Pepper | No-Greenhouse | Between days | Day (within Visit 2) | **0.023** |
| Bell Pepper | Non-Greenhouse | Between days | Day (within Visit 3) | **0.016** |
| Bell Pepper | Non-Greenhouse | Between visits | Visits 1–3 | **0.013** |
| Tomato | Greenhouse | Between days | Day (within Visit 1) | 0.259 |
| Tomato | Greenhouse | Between days | Day (within Visit 2) | **0.003** |
| Tomato | Greenhouse | Between days | Day (within Visit 3) | **0.016** |
| Tomato | Greenhouse | Between visits | Visits 1–3 | **<0.001** |
| Tomato | Non-Greenhouse | Between days | Day (within Visit 1) | **0.036** |
| Tomato | Non-Greenhouse | Between days | Day (within Visit 2) | **0.029** |
| Tomato | Non-Greenhouse | Between days | Day (within Visit 3) | **0.021** |
| Tomato | Non-Greenhouse | Between visits | Visits 1–3 | **<0.001** |
| Tomato vs. Bell Pepper | Greenhouse | Between companies | Visit 1 | **<0.001** |
| Tomato vs. Bell Pepper | Greenhouse | Between companies | Visit 2 | **<0.001** |
| Tomato vs. Bell Pepper | Greenhouse | Between companies | Visit 3 | **<0.001** |
| Tomato vs. Bell Pepper | Non-Greenhouse | Between companies | Visit 1 | **<0.001** |
| Tomato vs. Bell Pepper | Non-Greenhouse | Between companies | Visit 2 | **<0.001** |
| Tomato vs. Bell Pepper | Non-Greenhouse | Between companies | Visit 3 | **<0.001** |

**Footnote (S2b):** p-values reflect nonparametric comparisons. *Between-day* and *between-visit* analyses were conducted using the Kruskal–Wallis test on relative humidity. *Between-company* comparisons (Tomato vs. Bell Pepper), stratified by visit and location (Greenhouse vs. Non-Greenhouse), were conducted using the Mann–Whitney U test.
